# Beyond the Laboratory Report: Multidisciplinary Reassessment of Genetic Variant Classification

**DOI:** 10.64898/2026.12.08.26369308

**Authors:** Althea R. Smith, Tobias Brünger, Émile Moura Coelho da Silva, Sunanjay Bajaj, Ludovica Montanucci, Costin Leu, Gary Taylor, Jay Gavvala, Jordan Zeiger, Kate Richardson, Leslie Dunnington, Sophia Bradley Kulkarni, Blair Stevens, Michael Watkins, Matthew Wright, Jessica Bolen, David Rodriguez-Buritica, Sarah M. L. Wilson, Theresa Wittman, Jorge Patino, John Lindsey, Suad Siuffi Campo, Mary Kay Koenig, Rose Rogers, Samantha Montgomery, Chiamaka Onuigbo, Tran Le, Sunil Sheth, John Giang, Mahboobeh Mahdavinia, Laura V. Moore, Megan Wassef, Nivedita Thakur, Gretchen Von Allmen, Shelley Varnado, Laura S. Farach, Paul R. Hillman, Samden D. Lhatoo, Hope Northrup, Dennis Lal

## Abstract

The clinical significance of genetic findings may remain uncertain after laboratory reporting, and multidisciplinary review may help resolve these uncertainties and refine clinical interpretation. We conducted a retrospective evaluation of a newly established semi-monthly multidisciplinary Variant Management Conference (VMC) at UTHealth Houston between May 2024 and November 2025. Conference participants included submitting clinicians and specialists in clinical genetics, genetic counseling, adult and pediatric neurology, maternal-fetal medicine, molecular genetics, as well as variant scientists. Clinician-submitted variants were reviewed using the American College of Medical Genetics and Genomics/Association for Molecular Pathology (ACMG/AMP) criteria, applicable ClinGen updates, gene-disease validity evidence, alongside patient-specific clinical information. We described differences between original laboratory classifications and VMC recommendations, assessed attendee-reported learning, and anticipated clinical utility through post-conference surveys. Across 25 meetings, the VMC reviewed 70 variants from 56 patients. Cases were predominantly pediatric (66.1%), with diverse clinical presentations, most commonly epilepsy (30.4%), neurodevelopmental disorders (21.4%), and structural brain malformations (8.9%). Variant classification recommendations differed from the original reports for 28 of 70 variants (40.0%), and 23 of these 28 recommendations (82.1%) were changes from a variant of uncertain significance (VUS) to likely benign. Among the 59 attendee survey responses, 55 (93.2%) reported learning something new or clinically useful. Of the 24 care team responses, 19 anticipated benefits for communication with patients and families, 18 for case management, and 15 for diagnostic confidence. Multidisciplinary variant review frequently yielded recommendations that differed from laboratory classifications, with potential for implications for clinical care, while providing educational value.

## Introduction

Genetic testing has expanded substantially in clinical care, and variant interpretation remains a central challenge in clinical genetics [1]. Guidelines from the American College of Medical Genetics and Genomics and the Association for Molecular Pathology (ACMG/AMP) provide a standardized framework for classifying sequence variants into five categories, from benign to pathogenic [2]. The application of these guidelines continues to be refined through ClinGen guidance and gene- and disease-specific recommendations [3]. Evidence must be considered in relation to the disease mechanism, inheritance pattern, and available clinical information. Uncertain results or findings that do not explain a patient’s phenotype may require multidisciplinary discussion to clarify their clinical relevance and appropriate follow-up [4,5].

Despite refinements in interpretation guidelines, genetic testing frequently identifies variants of uncertain significance (VUS). Rates of inconclusive results vary with testing modality, reporting practices, and clinical context [1,6]. For example, in a large hereditary-disease panel-testing cohort, 41.0% of individuals had at least one VUS reported [6], while a separate study of 25,356 individuals undergoing genetic testing for neuromuscular disorders identified at least one VUS in 53% of individuals [44]. VUS can be difficult to interpret and communicate, particularly for clinicians without genetics training, and misinterpretation can lead to inappropriate clinical decisions [7,8,9]. Patients’ reactions to uncertain results also depend on their interpretation of the finding and the counseling they receive [10]. Uncertainty may arise beyond VUS, including when a reported pathogenic or likely pathogenic variant does not explain a patient’s presentation. The ACMG recommends that laboratories maintain policies for variant reevaluation and case-level reanalysis [11]. Disease-specific studies have proposed review intervals of approximately two to five years, but the appropriate interval and indications for review depend on context, and implementation varies in clinical settings [12,13,14,15,16].

A multidisciplinary review model is one strategy for reevaluating VUS. Such approaches have been previously described, including “VUS Rounds,” in which variants were collaboratively reviewed and assigned internal designations (“VUS Hot,” “True VUS,” and “VUS Cold”) to support interpretation and clinical follow-up [5]. These collaborative frameworks bring clinical, laboratory and research expertise together to interpret uncertain findings in the context of patient-specific information.

Here, we evaluated variants from clinical genetic testing reports submitted by clinicians to a multidisciplinary Variant Management Conference (VMC) at a large academic center between May 2024 and November 2025. Cases were referred when clinicians sought clarification of a VUS or questioned whether a reported pathogenic or likely pathogenic variant adequately explained a patient’s clinical presentation. We described discordance between original laboratory and VMC-recommended classifications, reviewed genetic and phenotypic evidence that contributed to VMC discussions, and assessed attendee-reported learning and anticipated clinical utility.

## Materials and Methods

This retrospective study was approved by the Institutional Review Board of The University of Texas Health Science Center at Houston (HSC-MS-23-1129).

### Study Design

The VMC at UTHealth Houston was a recurring semi-monthly multidisciplinary forum established to reevaluate genetic variants using current interpretation guidance and clinical information, and to educate healthcare providers (HCPs) about variant interpretation. The VMC was implemented as a clinical quality-improvement initiative.

HCPs across the institution submitted genetic variants that were previously identified through routine clinical genetic testing for evaluation in the VMC. HCPs sought clarification of whether a reported pathogenic or likely pathogenic variant supported the suspected diagnosis or requested clarification of the clinical significance of a VUS. The submitted variants represented a clinician-selected sample enriched for VUS and other challenging findings rather than a random sample of all reported variants. Negative genetic testing results were not reviewed in the VMC.

Submissions were completed using a HIPAA-compliant online form from May 2024 through November 2025 (Supplemental Document 1). The submitting HCP, or a designated colleague, was required to attend the VMC and present their patient’s clinical information, clearly defining the phenotype and highlighting its congruence or incongruence with the reported genotype. Two genetic counselors reviewed submissions and coordinated scheduling.

### Variant Pre-Curation

Before VMC discussion, each variant underwent structured pre-curation. Available genetic and clinical data were used to apply the ACMG/AMP framework and relevant ClinGen specifications, including gene-specific Variant Curation Expert Panel (VCEP) recommendations and adaptations of relevant criteria [2,3]. The most recent applicable guidance available at the time was used. Gene–disease validity was assessed using ClinGen curations, classifications aggregated by the Gene Curation Coalition (GenCC), and information from the Online Mendelian Inheritance in Man (OMIM) [17,18]. Variant allele frequencies were obtained from the Genome Aggregation Database (gnomAD v4.1.1), the Regeneron Genetics Center (RGC) Million Exome Variant Browser, and the All of Us Research Hub [19,20,21]. In silico scores considered for the application of PP3 and PP4 included REVEL, AlphaMissense, BayesDel, CADD, and EVE for variant-effect prediction, and SpliceAI for predicted splicing effects [22,23,24,25,26,27]. PP3 and BP4 were applied at evidence strengths corresponding to the calibrated score thresholds provided in Pejaver et al. [43], unless otherwise specified by the relevant VCEP. Genetic constraint was evaluated at the gene level using missense Z-scores and at the regional level using missense tolerance ratio (MTR) scores [19,28]. ClinVar was queried for submitted variant classifications and supporting information [29]. The Pathogenic Enriched Region (PER) Viewer was used to examine regions enriched for pathogenic variants across paralogous protein sequences [30]. The Genomics to Proteins (G2P) Portal was used to visualize pathogenic and population variants in the context of protein structure and to assess whether variants were located in a mutational hot spot or critical functional domain, informing application of the ACMG/AMP PM1 criterion [31]. In addition to reviewing internal variant–phenotype databases, we searched the published literature to characterize the phenotypic spectrum associated with reported variants.

Two genetic counselors compiled the genetic evidence and a summary of the patient’s clinical phenotype and family history, then reviewed these materials with a multidisciplinary team comprising one variant scientist, one bioinformatician, and one geneticist. Following consensus, variants were assigned a preliminary classification recommendation (benign, likely benign, VUS, likely pathogenic or pathogenic) using the point-based framework described by Tavtigian *et al.* [32].

### VMC Workflow

After pre-curation, the team discussed submitted cases semi-monthly during the virtual VMC. The submitting HCP presented an overview of the patient’s clinical features, while a genetic counselor presented the curated genetic evidence. This was followed by collaborative discussion including clinical input from the treating HCP, resulting in a final VMC classification recommendation. The submitting HCP, along with other clinicians and trainees in attendance, also had the opportunity to ask questions and provide input regarding clinical management, including consideration of additional genetic testing. At the conclusion of each VMC, attendees were invited to complete an online survey administered through REDCap to assess perceived learning and anticipated clinical utility (Supplemental Document 2) [33].

### Retrospective Review and Analysis

We retrospectively reviewed genetic evidence for variants discussed in the VMC. Immediately after each VMC session had concluded and the final classification recommendation had been documented, the two attending genetic counselors and one bioinformatician who had participated in the conference jointly annotated each variant using 15 predefined discussion factors. These annotations characterized the evidence and considerations discussed during the conference, as detailed in Supplemental Table 2. Using the case slides to support their review, the reviewers reached consensus on the relative importance of each factor in the discussion and final variant classification. The frequency of each discussion factor was then calculated based on the number of variants for which it was recorded, regardless of its rank within an individual case. The coding and ranking were performed solely for descriptive analysis after classification had been finalized and did not contribute to or alter the classification recommendation.

Clinical presentations for each case were reviewed and categorized into five groups (epilepsy, structural brain malformation, neurodevelopmental disorder, neuromuscular disorder, and other). When patients exhibited features spanning multiple categories, the group most closely reflecting the overall clinical presentation was assigned. A VMC recommendation was considered discordant when it differed from the original laboratory classification, including changes between likely pathogenic and pathogenic. This outcome describes conference recommendations rather than completed laboratory reclassifications.

Post-conference surveys assessed perceived learning and anticipated utility. A survey was disseminated after each VMC held between May 2024 and November 2025. All clinical team members were eligible to complete the survey each time they attended the conference. Positive responses to the six prospective care-team items combined “Likely” and “Very Likely.” Percentages used the 24 care-team responses with complete data for all six items as the denominator. Visualizations were created using ggplot2 within R version 4.5.2 [34].

## Results

### Study Cohort

Between May 2024 and November 2025, 70 genetic variants from 56 patients were discussed in the VMC (Figure 1), with some reports including multiple variants. The 70 variants spanned 64 unique genes and were identified across multiple testing modalities, including exome sequencing (48.2%, 27/56), genome sequencing (23.2%, 13/56), multi-gene panels (26.8%, 15/56), or single gene testing (1.8%, 1/56) (Supplemental Table 1). Genetic test reports were predominantly issued in 2024 and 2025 (71.4%, 40/56), whereas 26.8% (15/56) were issued before 2024 and the report year was unknown for one report (1.8%, 1/56) (Supplemental Table 1).

**Figure 1.**
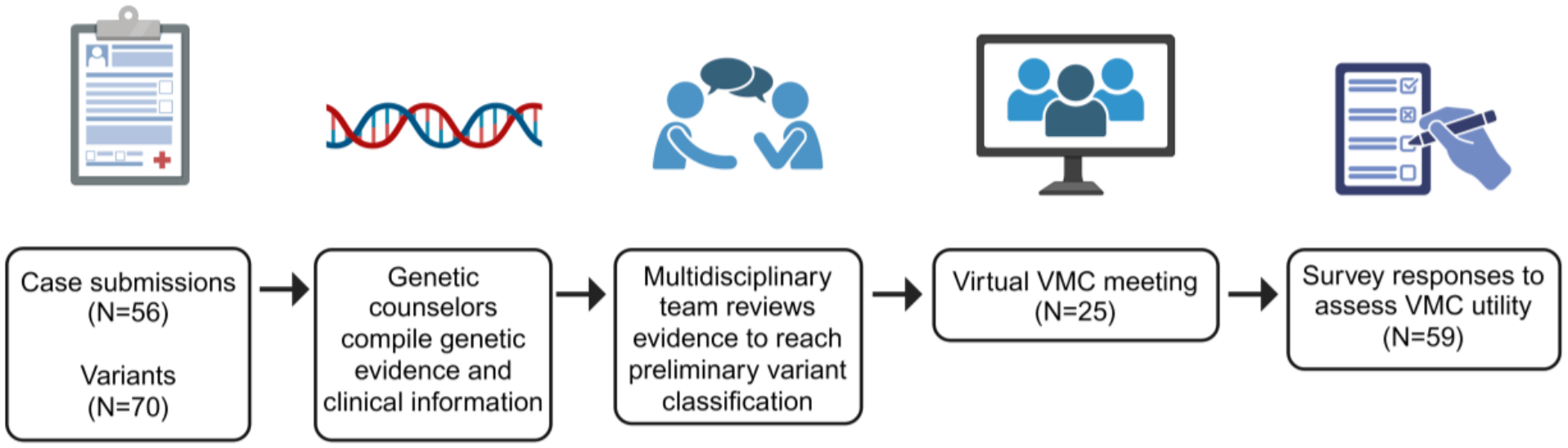
VMC workflow. Across 25 virtual meetings, the VMC reviewed 70 variants from 56 patients. Clinicians submitted cases using a standardized form (Supplemental Document 1). Genetic counselors compiled clinical and genetic evidence. A multidisciplinary team reviewed the material and agreed on a preliminary recommendation. The conference members discussed each case and agreed upon a final VMC recommendation. Attendees completed post-conference surveys (Supplemental Document 2).

Cases were primarily pediatric (66.1%, 37/56), followed by adult (25.0%, 14/56) and prenatal (8.9%, 5/56). Clinical indications spanned a broad phenotypic spectrum, including epilepsy (30.4%, 17/56), neurodevelopmental disorders without epilepsy (21.4%, 12/56), structural brain malformations (8.9%, 5/56), neuromuscular disorders (5.4%, 3/56), and other (33.9%, 19/56) (Supplemental Table 1).

### Discordance Between Laboratory Classifications and VMC Recommendations

Clinicians commonly submitted cases to determine whether a reported variant plausibly explained the patient’s phenotype or to clarify uncertain findings. Most variants were originally classified by the reporting laboratory as VUS (81.4%, 57/70). The remainder were pathogenic (7.1%, 5/70) or likely pathogenic (11.4%, 8/70) (Supplemental Table 1). Following multidisciplinary review, VMC recommendations differed from the original classifications for 40.0% (28/70) of variants, while 60.0% (42/70) were unchanged (Figure 2a). Most discordant recommendations were VUS to likely benign changes (82.1%, 23/28). Pathogenic or likely pathogenic to VUS changes accounted for 10.7% (3/28), while likely pathogenic to likely benign and likely pathogenic to pathogenic each represented 3.6% (1/28) of discordant recommendations (Figure 2b).

**Figure 2.**
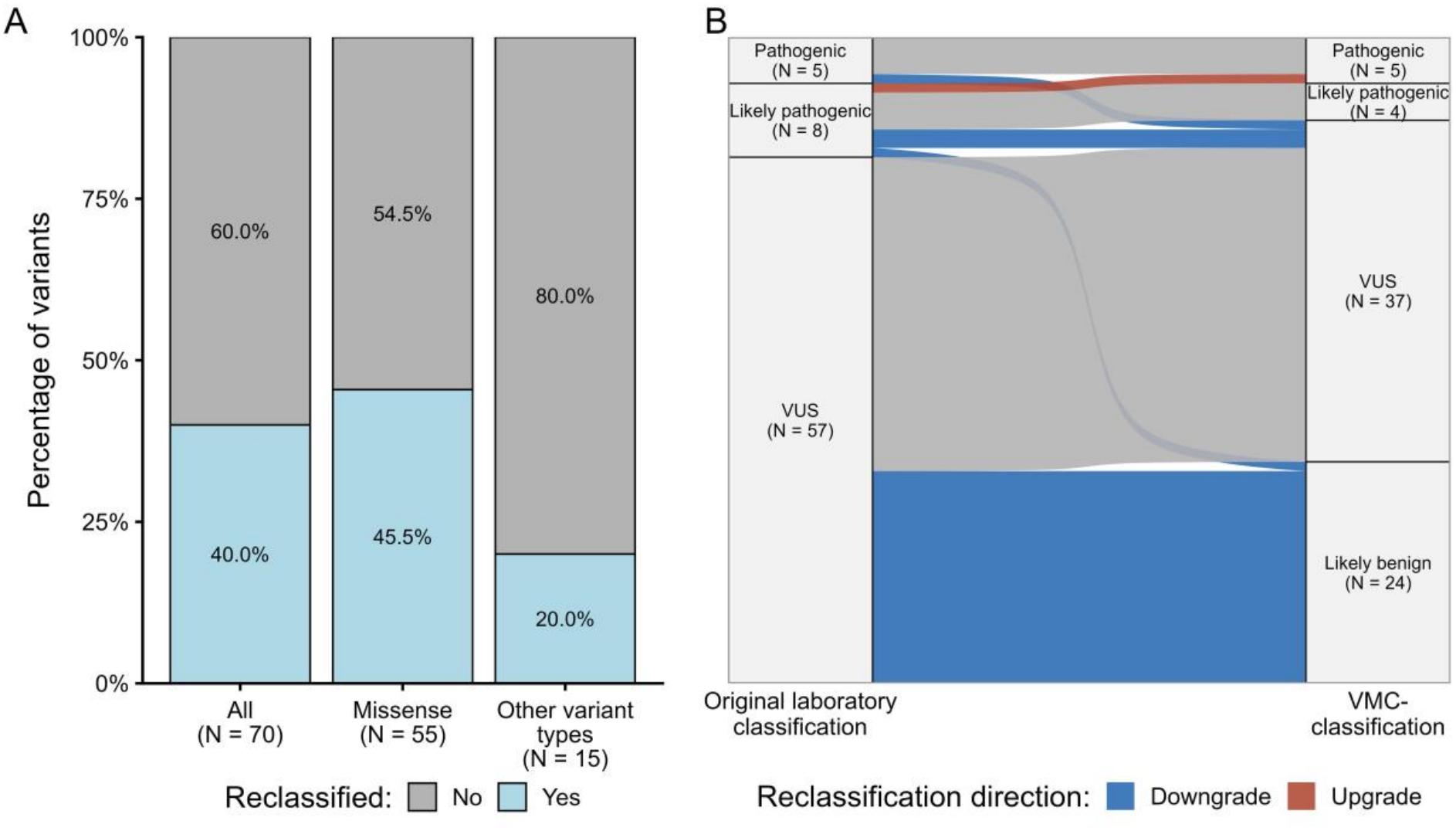
Original laboratory classifications and VMC recommendations. (a) Recommendations differed from the original laboratory classifications for 28/70 variants (40.0%) and were unchanged for 42/70 (60.0%). (b) Transitions from original laboratory classifications to VMC recommendations. Of 28 discordant recommendations, 23 were VUS to likely benign, three were pathogenic or likely pathogenic to VUS, one was likely pathogenic to likely benign, and one was likely pathogenic to pathogenic.

### Evidence Considered During VMC Review

We retrospectively ranked 15 discussion factors to describe the evidence perceived to be most influential in variant classification recommendations (Figure 3a, Supplemental Table 2). These factors included formal ACMG/AMP evidence categories as well as additional factors relevant to interpretation that are not formally scored under the ACMG/AMP framework. The rankings reflected reviewer impressions of the discussion and were not used to assign ACMG/AMP evidence strength.

**Figure 3.**
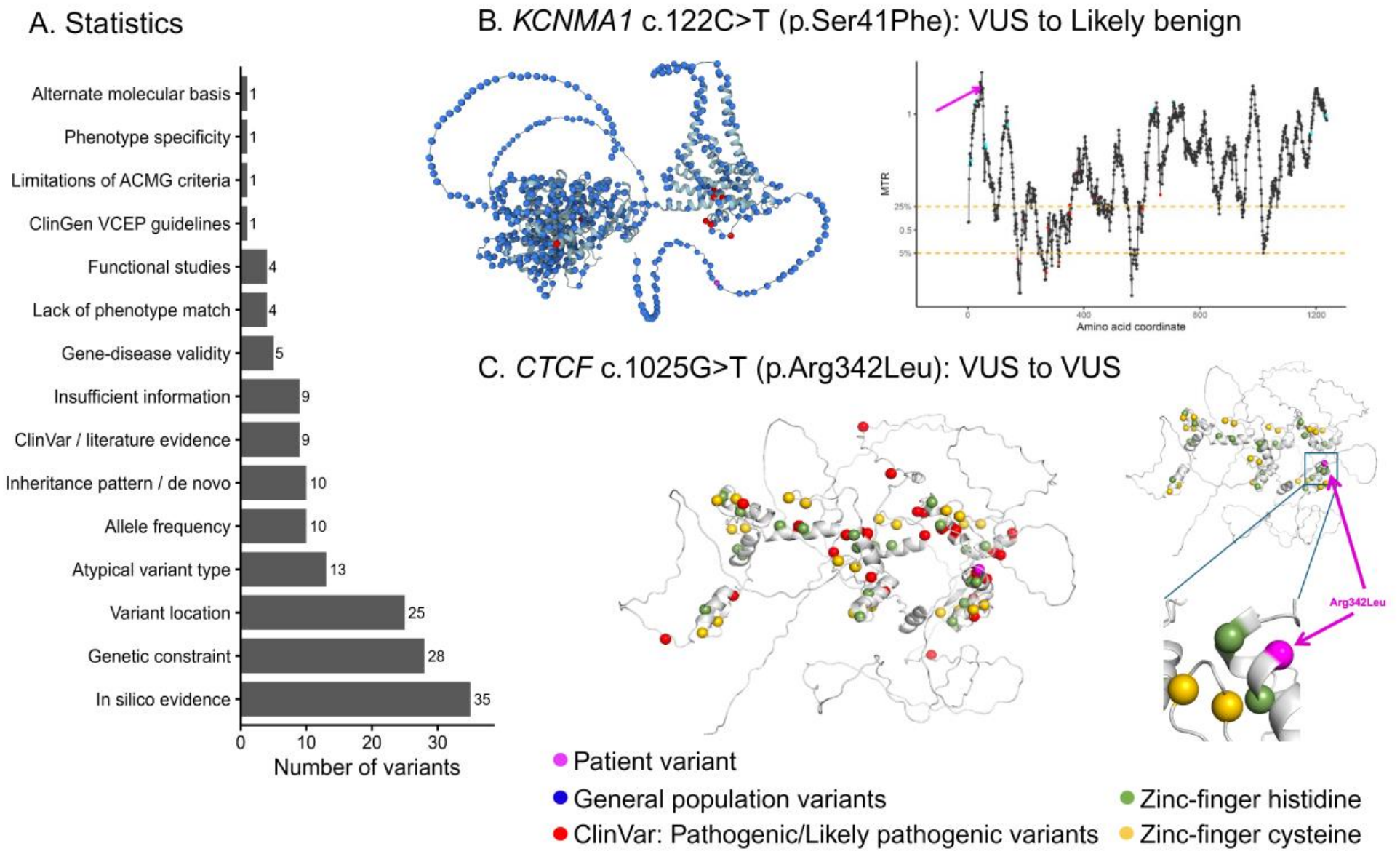
Discussion factors and protein location of selected variants. (a) Frequency of recorded discussion factors among 70 variants. Multiple factors were recorded for each variant, and percentages do not sum to 100%. The factor labels reflect retrospective reviewer impressions and were not used as ACMG/AMP evidence weights. Computational prediction, genetic constraint, and variant location were recorded for 35 (50.0%), 28 (40.0%), and 25 (35.7%) variants, respectively. (b) Regional MTR context for *KCNMA1* p.Ser41Phe. The recorded MTR was 1.11. Application of BS1 supported a likely benign classification. The local MTR score was reviewed, but it did not meet criteria for use as additional evidence. (c) Zinc-finger domain context for *CTCF* p.Arg342Leu, which remained a VUS. The variant’s structural location was reviewed but did not meet criteria for additional ACMG/AMP evidence.

The most frequently recorded discussion factors were computational prediction scores (50.0%, 35/70), genetic constraint (40.0%, 28/70), and variant location (35.7%, 25/70). Allele frequency was recorded as a discussion factor for 14.3% of variants (10/70). The 15 predefined discussion factors and their descriptions are provided in Supplemental Table 2.

The following three cases illustrate how the VMC evaluated different types of evidence to inform classification recommendations. For the *KCNMA1* and *CTCF* variants, protein structure visualization and variant location provided additional context for interpretation. The *MAST1* case highlights the importance of considering the gene’s disease mechanism in variant interpretation.

### Case 1 *KCNMA1*

A heterozygous *KCNMA1* variant, c.122C>T (p.Ser41Phe), was identified through an epilepsy panel and classified by the laboratory as a VUS (Supplemental Table 1). The patient’s family history was notable for epilepsy in a grandparent. Further evaluation was requested to clarify the relevance of this finding for diagnosis and treatment.

The VMC recommended a likely benign classification. The variant was observed 42 times in gnomAD v4.1.1, with an overall allele frequency of 2.69 × 10⁻⁵ and an Admixed American allele frequency of 4.7 × 10⁻⁴. Using the CardioDB allele-frequency calculator [45], we assumed monoallelic inheritance, a pediatric epilepsy prevalence of 1:200 [46], a conservative *KCNMA1* contribution of 1% (two of 522 cases with unexplained pediatric-onset epilepsy) [47], complete penetrance, and a maximum allelic contribution of 1. These assumptions yielded a provisional BS1 threshold of 2.5 × 10⁻⁵. The variant’s Admixed American allele frequency exceeded this threshold 18.8-fold and the highest reported gnomAD frequency among ClinVar pathogenic/likely pathogenic *KCNMA1* variants (1.86 × 10⁻⁶) approximately 253-fold, supporting application of BS1 (−4 points). Gene-level missense constraint (missense Z-score, 6.53) and local MTR (1.11) were also reviewed (Figure 3b). The recorded total of −4 points was consistent with a likely benign classification under the point-based framework used [32]. Local constraint and structural observations were considered as supporting context but were not used as additional benign evidence.

### Case 2 *CTCF*

Genome sequencing identified a *de novo* heterozygous variant in *CTCF*, c.1025G>T (p.Arg342Leu), classified by the laboratory as a VUS. The patient’s clinical features included developmental delay and congenital anomalies.

Following review at the VMC, the variant remained classified as a VUS. Alternative missense substitutions at the same residue, p.Arg342Cys and p.Arg342His, were classified as pathogenic or likely pathogenic in ClinVar and supported application of PM5 (+2 points; ClinVar Variation IDs 429261 and 1220439) [36]. The variant was *de novo* with confirmed parentage, and the VMC assigned PS2_Moderate (+2 points) [37]. The variant was absent from general population databases, supporting application of PM2_Supporting (+1 point) [38]. The protein contains 11 zinc-finger domains, and the variant’s location was reviewed as structural context (Figure 3c) [39]. No additional ACMG/AMP criterion was applied based on this information. The total score of five points was consistent with a VUS classification [32].

### Case 3 *MAST1*

Genome sequencing reanalysis identified a heterozygous variant in *MAST1*, c.3404_3405del (p.Arg1135fs*11), classified by the laboratory as a VUS. The patient’s clinical features included autism spectrum disorder and speech delay.

The variant remained classified as a VUS following VMC review. It was not observed in the population databases reviewed, meeting PM2_Supporting (+1 point) [38]. Although the frameshift introduces a premature termination codon, PVS1 was not applied because a loss-of-function disease mechanism has not been established [40]. The pLI score (1.0) indicated that *MAST1* is intolerant to loss of function, but this was not sufficient to support application of PVS1. Published disease-associated *MAST1* variants include missense substitutions and in-frame deletions [41]. The variant therefore remained a VUS (+1 point), with reassessment recommended as evidence on *MAST1*-related disease mechanisms evolves.

### Attendee Reported Learning and Anticipated Clinical Utility

Across 59 submitted survey responses, 55 (93.2%) indicated that attendees had learned something new or clinically useful (Figure 4a). Responses were received from neurology (23.7%, 14/59), prenatal genetics (16.9%, 10/59), and medical genetics (59.3%, 35/59). Areas of learning included application of variant interpretation guidelines (64.4%, 38/59), disease mechanisms (44.1%, 26/59), and clinical presentations of genetic disorders (35.6%, 21/59) (Figure 4b). Of the 59 responses, 25 were from members of the clinical teams that submitted cases for VMC review. Of these, 24 provided responses to all six clinical impact items. Among these responses, 19 (79.2%) anticipated that the discussion would inform communication with patients and families, 18 (75.0%) anticipated improved ability to manage the case, and 15 (62.5%) anticipated greater diagnostic confidence. Additional genetic testing, reconsideration of the diagnosis, and consideration of management changes were each anticipated in 10/24 responses (41.7%) (Figure 4c).

**Figure 4.**
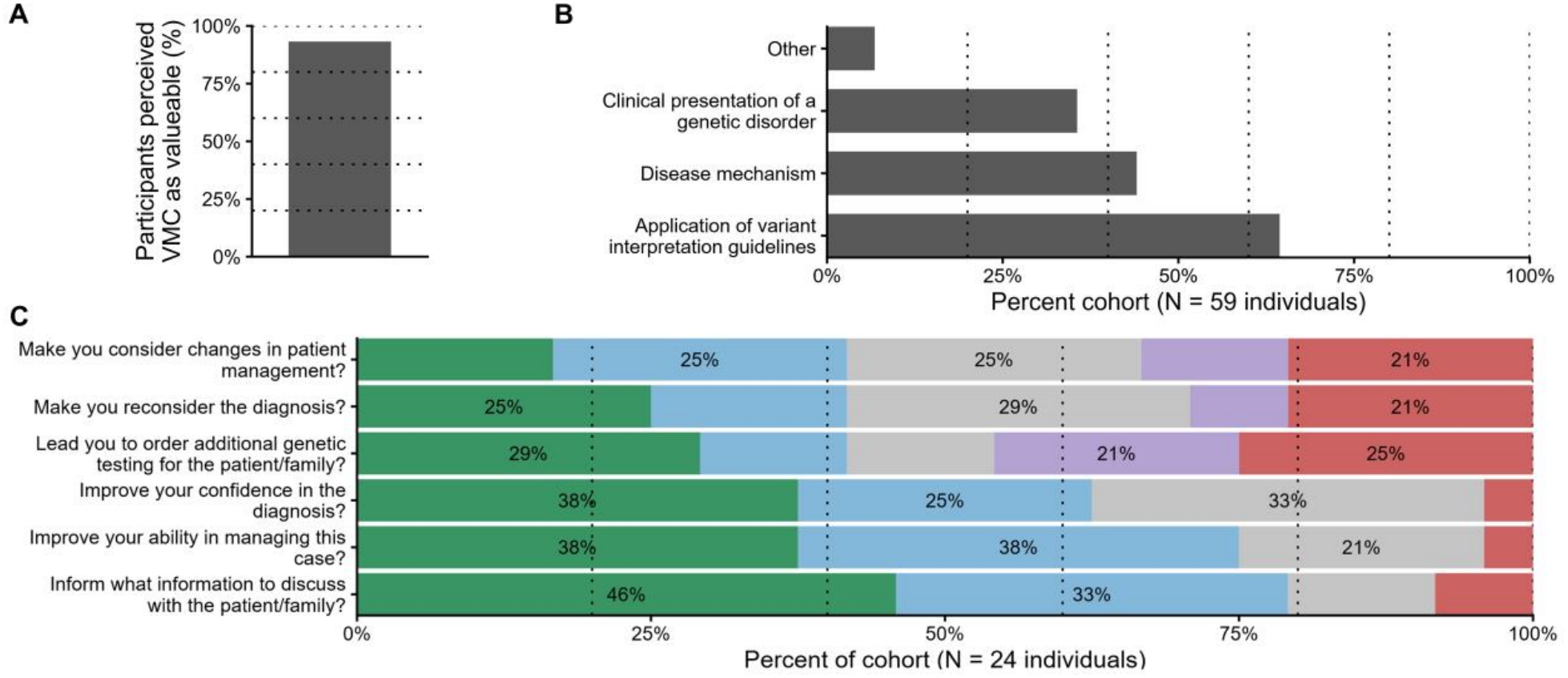
Attendee-reported learning and anticipated clinical utility. (a) Learning something new or clinically useful was reported in 55/59 survey responses (93.2%). (b) Areas of learning included variant interpretation guidelines (38/59, 64.4%), disease mechanisms (26/59, 44.1%), clinical presentations (21/59, 35.6%), and other topics (4/59, 6.8%). Respondents could select more than one topic. (c) Responses to six prospective clinical impact items (N=24). Positive responses combined “Likely” and “Very Likely”: communication with patients/families, 19/24 (79.2%), case management, 18/24 (75.0%), diagnostic confidence, 15/24 (62.5%), and additional testing, diagnostic reconsideration, and consideration of management changes, each 10/24 (41.7%). Responses may include multiple submissions from the same attendee and reflect anticipated rather than confirmed clinical actions.

## Discussion

Systematically, we describe a multidisciplinary VMC as a structured clinical model for reviewing previously reported genetic variants. Genetic test results may remain difficult to interpret after laboratory reporting, particularly when a variant is classified as a VUS, a reported pathogenic or likely pathogenic variant does not explain the patient’s phenotype, or when new evidence becomes available [2,8]. VMC-recommended classifications differed from the original laboratory reports for 28 of 70 variants (40.0%). These recommendations identified differences in classification for further review but did not establish that the original classifications were incorrect.

The frequency of discordant recommendations should be interpreted in the context of the VMC referral process. Cases were submitted because clinicians needed clarification of a prior genetic result, questioned whether the reported variant was consistent with the patient’s phenotype, or considered whether updated evidence could change interpretation. Because cases were referred to the VMC for specific questions, the cohort is not representative of all reported variants, and conference recommendations are not directly comparable with laboratory reclassification or diagnostic reanalysis rates. Most discordant recommendations involved a change from VUS to likely benign. These may help clinicians reconsider a finding’s relevance, but their effects on diagnostic decisions, patient uncertainty and subsequent care were not assessed.

Our findings build on the multidisciplinary VUS Rounds model described by Horowitz and colleagues, which used internal “VUS Hot,” “True VUS,” and “VUS Cold” categories to characterize unresolved VUS and guide additional evaluation or deprioritization [5]. Our VMC followed the same principle of combining variant evidence and clinical context, using ACMG/AMP-based classification recommendations, and reviewing both VUS and pathogenic or likely pathogenic findings whose relevance to the patient’s presentation was uncertain. This provided a setting for post-report review of variants with a range of original classifications. Although an unresolved VUS may prompt targeted follow-up to clarify its significance, it should not by itself guide clinical management [2]. The interdisciplinary format also responds to reported needs for interpretation support and education among clinicians and genetic counselors [8,42,4]. Survey responses indicated learning about variant interpretation, disease mechanisms and clinical presentations, and anticipated benefits for communication and case management. These responses support further evaluation of the VMC as an educational and decision-support model.

Beyond its impact on variant interpretation, the VMC model demonstrates a practical framework for integrating diverse expertise into genomic medicine in a manner that supports both clinical care and provider education. By leveraging existing institutional expertise and incorporating multidisciplinary discussion into routine clinical and educational activities, this approach has the potential to be implemented across a variety of practice settings, including through virtual participation and interinstitutional collaboration. As genomic testing continues to expand across specialties, structured multidisciplinary review may serve as an important mechanism to enhance interpretation quality, support clinician decision-making, and improve communication with patients and families. The educational benefits observed among participants further suggest that the value of this model extends beyond individual case review, fostering broader genomic literacy and confidence in the use of genetic information. Future work should evaluate implementation strategies across diverse healthcare environments and prospectively assess the downstream effects of multidisciplinary recommendations on clinical management and patient outcomes.

Several limitations should be considered. First, this was a single-center experience at an academic institution with access to genetic counselors, bioinformaticians, and clinicians experienced in neurogenetic disorders. Implementation may differ in settings without similar resources. Second, provider-initiated submission enriched the cohort for complex or uncertain findings, so the frequency of classification differences may not reflect the broader population of reported variants. When VMC recommendations differed from the original laboratory classifications, contact with the laboratories and any feedback received were not documented.

Therefore, we could not determine whether the laboratory classification would have been adjusted after review of the VMC interpretation. Finally, retrospective ranking of discussion factors reflected reviewer impressions rather than formal measures of their contribution to the final recommendation.

The VMC provided a structured process for reassessing previously reported genetic findings using current variant evidence and the patient’s clinical presentation. In this referral-based cohort, VMC recommendations often differed from the original laboratory classifications, and attendees reported educational benefits and anticipated value for patient communication and case management. Future work should evaluate how often VMC recommendations are adopted by laboratories and care teams, whether recommended follow-up is completed, and how this model affects clinical care and patient outcomes.

## Data Availability

All relevant data are included in the supplemental material.

## Code Availability

The code used to generate the figures is available from the corresponding author upon request.

**Althea R. Smith:** Data curation, Formal analysis, Investigation, Project administration, Writing – original draft, Writing – review & editing. **Tobias Brünger:** Data curation, Formal analysis, Investigation, Software, Visualization, Writing – review & editing. **Émile Moura Coelho da Silva:** Data curation, Formal analysis, Investigation, Project administration, Writing – original draft, Writing – review & editing. **Sunanjay Bajaj:** Investigation, Resources, Writing – review & editing. **Ludovica Montanucci:** Investigation, Visualization. **Costin Leu:** Investigation. **Gary Taylor:** Software. **Jay Gavvala:** Data curation, Writing – review & editing. **Jordan Zeiger:** Data curation, Writing – review & editing. **Kate Richardson:** Data curation, Writing – review & editing. **Leslie Dunnington:** Data curation, Writing – review & editing. **Sophia Bradley Kulkarni:** Data curation, Writing – review & editing. **Blair Stevens:** Data curation, Writing – review & editing. **Michael Watkins:** Data curation, Writing – review & editing. **Matthew Wright:** Data curation, Writing – review & editing. **Jessica Bolen:** Data curation, Writing – review & editing. **David Rodriguez-Buritica:** Data curation, Writing – review & editing. **Sarah M. L. Wilson:** Data curation, Writing – review & editing. **Theresa Wittman:** Data curation, Writing – review & editing. **Jorge Patino:** Data curation, Writing – review & editing. **John Lindsey:** Data curation, Writing – review & editing. **Suad Siuffi Campo:** Data curation, Writing – review & editing. **Mary Kay Koenig:** Data curation, Writing – review & editing. **Rose Rogers:** Data curation, Writing – review & editing. **Samantha Montgomery:** Data curation, Writing – review & editing. **Chiamaka Onuigbo:** Data curation, Writing – review & editing. **Tran Le:** Data curation, Writing – review & editing. **Sunil Sheth:** Data curation, Writing – review & editing. **John Giang:** Data curation, Writing – review & editing. **Mahboobeh Mahdavinia:** Data curation, Writing – review & editing. **Laura V. Moore:** Data curation, Writing – review & editing. **Megan Wassef:** Data curation, Writing – review & editing. **Nivedita Thakur:** Data curation, Writing – review & editing. **Gretchen Von Allmen:** Data curation, Writing – review & editing. **Shelley Varnado:** Data curation, Writing – review & editing. **Laura S. Farach:** Data curation, Writing – review & editing. **Paul R. Hillman:** Data curation, Writing – review & editing. **Samden D. Lhatoo:** Data curation, Writing – review & editing. **Hope Northrup:** Data curation, Writing – review & editing. **Dennis Lal:** Conceptualization, Investigation, Supervision, Validation, Writing – review & editing.

## Ethical Approval

This survey was conducted as part of a clinical quality improvement initiative evaluating the variant management conference. It collected feedback from participating healthcare professionals on educational value and perceived implications for clinical practice. No names, contact details, or patient identifiers were collected.

## References

1. Rehm HL, Alaimo JT, Aradhya S, Bayrak-Toydemir P, Best H, Brandon R, et al. The landscape of reported VUS in multi-gene panel and genomic testing: Time for a change. Genet Med. 2023;25:100947. 10.1016/j.gim.2023.100947.

2. Richards S, Aziz N, Bale S, Bick D, Das S, Gastier-Foster J, et al. Standards and guidelines for the interpretation of sequence variants: a joint consensus recommendation of the American College of Medical Genetics and Genomics and the Association for Molecular Pathology. Genet Med. 2015;17:405–424. 10.1038/gim.2015.30.

3. Clinical Genome Resource. ClinGen variant classification guidance. https://clinicalgenome.org/tools/clingen-variant-classification-guidance/ (accessed 14 September 2026).

4. Wain KE, Azzariti DR, Goldstein JL, Johnson AK, Krautscheid P, Lepore B, et al. Variant interpretation is a component of clinical practice among genetic counselors in multiple specialties. Genet Med. 2020;22:785–792. 10.1038/s41436-019-0705-9.

5. Horowitz K, Fotopoulos NH, Mistry AJ, Simo J, Medeiros M, Bucco ID, et al. Enhancing variant of uncertain significance (VUS) interpretation in neurogenetics: collaborative experiences from a tertiary care centre. J Med Genet. 2025;62:37–45. 10.1136/jmg-2024-110122.

6. Chen E, Facio FM, Aradhya KW, Rojahn S, Hatchell KE, Aguilar S, et al. Rates and Classification of Variants of Uncertain Significance in Hereditary Disease Genetic Testing. JAMA Netw Open. 2023;6:e2339571. 10.1001/jamanetworkopen.2023.39571.

7. Macklin SK, Jackson JL, Atwal PS, Hines SL. Physician interpretation of variants of uncertain significance. Fam Cancer. 2019;18:121–126. 10.1007/s10689-018-0086-2.

8. Berrios C, Hurley EA, Willig L, Thiffault I, Saunders C, Pastinen T, et al. Challenges in genetic testing: clinician variant interpretation processes and the impact on clinical care. Genet Med. 2021;23:2289–2299. 10.1038/s41436-021-01267-x.

9. Menke C, Nagaraj CB, Dawson B, He H, Tawde S, Wakefield EG. Understanding and interpretation of a variant of uncertain significance (VUS) genetic test result by pediatric providers who do not specialize in genetics. J Genet Couns. 2021;30:1559–1569. 10.1002/jgc4.1422.

10. Mighton C, Shickh S, Uleryk E, Pechlivanoglou P, Bombard Y. Clinical and psychological outcomes of receiving a variant of uncertain significance from multigene panel testing or genomic sequencing: a systematic review and meta-analysis. Genet Med. 2021;23:22–33. 10.1038/s41436-020-00957-2.

11. Deignan JL, Chung WK, Kearney HM, Monaghan KG, Rehder CW, Chao EC, et al. Points to consider in the reevaluation and reanalysis of genomic test results: a statement of the American College of Medical Genetics and Genomics (ACMG). Genet Med. 2019;21:1267–1270. 10.1038/s41436-019-0478-1.

12. SoRelle JA, Thodeson DM, Arnold S, Gotway G, Park JY. Clinical Utility of Reinterpreting Previously Reported Genomic Epilepsy Test Results for Pediatric Patients. JAMA Pediatr. 2019;173:e182302. 10.1001/jamapediatrics.2018.2302.

13. Sarquella-Brugada G, Fernandez-Falgueras A, Cesar S, Arbelo E, Coll M, Perez-Serra A, et al. Clinical impact of rare variants associated with inherited channelopathies: a 5-year update. Hum Genet. 2022;141:1579–1589. 10.1007/s00439-021-02370-4.

14. Fernandez-Falgueras A, Coll M, Iglesias A, Tiron C, Campuzano O, Brugada R. The importance of variant reinterpretation in inherited cardiovascular diseases: Establishing the optimal timeframe. PLoS One. 2024;19:e0297914. 10.1371/journal.pone.0297914.

15. Chisholm C, Daoud H, Ghani M, Mettler G, McGowan-Jordan J, Sinclair-Bourque L, et al. Reinterpretation of sequence variants: one diagnostic laboratory’s experience, and the need for standard guidelines. Genet Med. 2018;20:365–368. 10.1038/gim.2017.191.

16. Vears DF, Sénécal K, Borry P. Genetic health professionals’ experiences with initiating reanalysis of genomic sequence data. Fam Cancer. 2020;19:273–280. 10.1007/s10689-020-00172-7.

17. DiStefano MT, Goehringer S, Babb L, Alkuraya FS, Amberger J, Amin M, et al. The Gene Curation Coalition: A global effort to harmonize gene-disease evidence resources. Genet Med. 2022;24:1732–1742. 10.1016/j.gim.2022.04.017.

18. Amberger JS, Bocchini CA, Schiettecatte F, Scott AF, Hamosh A. OMIM.org: Online Mendelian Inheritance in Man (OMIM®), an online catalog of human genes and genetic disorders. Nucleic Acids Res. 2015;43:D789–98. 10.1093/nar/gku1205.

19. Karczewski KJ, Francioli LC, Tiao G, Cummings BB, Alföldi J, Wang Q, et al. The mutational constraint spectrum quantified from variation in 141,456 humans. Nature. 2020;581:434–443. 10.1038/s41586-020-2308-7.

20. Sun KY, Bai X, Chen S, Bao S, Zhang C, Kapoor M, et al. A deep catalogue of protein-coding variation in 983,578 individuals. Nature. 2024;631:583–592. 10.1038/s41586-024-07556-0.

21. All of Us Research Program Genomics Investigators. Genomic data in the All of Us Research Program. Nature. 2024;627:340–346. 10.1038/s41586-023-06957-x.

22. Ioannidis NM, Rothstein JH, Pejaver V, Middha S, McDonnell SK, Baheti S, et al. REVEL: An Ensemble Method for Predicting the Pathogenicity of Rare Missense Variants. Am J Hum Genet. 2016;99:877–885. 10.1016/j.ajhg.2016.08.016.

23. Cheng J, Novati G, Pan J, Bycroft C, Žemgulytė A, Applebaum T, et al. Accurate proteome-wide missense variant effect prediction with AlphaMissense. Science. 2023;381:eadg7492. 10.1126/science.adg7492.

24. Feng BJ. PERCH: A Unified Framework for Disease Gene Prioritization. Hum Mutat. 2017;38:243–251. 10.1002/humu.23158.

25. Kircher M, Witten DM, Jain P, O’Roak BJ, Cooper GM, Shendure J. A general framework for estimating the relative pathogenicity of human genetic variants. Nat Genet. 2014;46:310–315. 10.1038/ng.2892.

26. Frazer J, Notin P, Dias M, Gomez A, Min JK, Brock K, et al. Disease variant prediction with deep generative models of evolutionary data. Nature. 2021;599:91–95. 10.1038/s41586-021-04043-8.

27. Jaganathan K, Kyriazopoulou Panagiotopoulou S, McRae JF, Darbandi SF, Knowles D, Li YI, et al. Predicting Splicing from Primary Sequence with Deep Learning. Cell. 2019;176:535–548.e24. 10.1016/j.cell.2018.12.015.

28. Traynelis J, Silk M, Wang Q, Berkovic SF, Liu L, Ascher DB, et al. Optimizing genomic medicine in epilepsy through a gene-customized approach to missense variant interpretation. Genome Res. 2017;27:1715–1729. 10.1101/gr.226589.117.

29. Landrum MJ, Lee JM, Benson M, Brown GR, Chao C, Chitipiralla S, et al. ClinVar: improving access to variant interpretations and supporting evidence. Nucleic Acids Res. 2018;46:D1062–D1067. 10.1093/nar/gkx1153.

30. Pérez-Palma E, May P, Iqbal S, Niestroj LM, Du J, Heyne HO, et al. Identification of pathogenic variant enriched regions across genes and gene families. Genome Res. 2020;30:62–71. 10.1101/gr.252601.119.

31. Kwon S, Safer J, Nguyen DT, Hoksza D, May P, Arbesfeld JA, et al. Genomics 2 Proteins portal: a resource and discovery tool for linking genetic screening outputs to protein sequences and structures. Nat Methods. 2024;21:1947–1957. 10.1038/s41592-024-02409-0.

32. Tavtigian SV, Harrison SM, Boucher KM, Biesecker LG. Fitting a naturally scaled point system to the ACMG/AMP variant classification guidelines. Hum Mutat. 2020;41:1734–1737. 10.1002/humu.24088.

33. Harris PA, Taylor R, Minor BL, Elliott V, Fernandez M, O’Neal L, et al. The REDCap consortium: Building an international community of software platform partners. J Biomed Inform. 2019;95:103208. 10.1016/j.jbi.2019.103208.

34. R Core Team. R: a language and environment for statistical computing. Vienna: R Foundation for Statistical Computing; 2025. https://www.R-project.org/.

35. Popejoy AB, Ritter DI, Crooks K, Currey E, Fullerton SM, Hindorff LA, et al. The clinical imperative for inclusivity: Race, ethnicity, and ancestry (REA) in genomics. Hum Mutat. 2018;39:1713–1720. 10.1002/humu.23644.

36. National Center for Biotechnology Information. ClinVar. https://www.ncbi.nlm.nih.gov/clinvar/ (accessed 14 September 2026).

37. ClinGen Sequence Variant Interpretation Working Group. SVI recommendation for de novo criteria PS2/PM6. Version 1.1. 2021.https://www.clinicalgenome.org/site/assets/files/3461/svi_proposal_for_de_novo_criteria_v1_1.pdf (accessed 14 September 2026).

38. ClinGen Sequence Variant Interpretation Working Group. SVI recommendation for absence/rarity criterion PM2. Version 1.0. 2020. https://www.clinicalgenome.org/site/assets/files/5182/pm2_-_svi_recommendation_-_approved_sept2020.pdf (accessed 14 September 2026).

39. Valverde de Morales HG, Wang HV, Garber K, Cheng X, Corces VG, Li H. Expansion of the genotypic and phenotypic spectrum of CTCF-related disorder guides clinical management: 43 new subjects and a comprehensive literature review. Am J Med Genet A. 2023;191:718–729. 10.1002/ajmg.a.63065.

40. Abou Tayoun AN, Pesaran T, DiStefano MT, Oza A, Rehm HL, Biesecker LG, et al. Recommendations for interpreting the loss of function PVS1 ACMG/AMP variant criterion. Hum Mutat. 2018;39:1517–1524. 10.1002/humu.23626.

41. Tripathy R, Leca I, van Dijk T, Weiss J, van Bon BW, Sergaki MC, et al. Mutations in MAST1 Cause Mega-Corpus-Callosum Syndrome with Cerebellar Hypoplasia and Cortical Malformations. Neuron. 2018;100:1354–1368.e5. 10.1016/j.neuron.2018.10.044.

42. Schaibley VM, Ramos IN, Woosley RL, Curry S, Hays S, Ramos KS. Limited Genomics Training Among Physicians Remains a Barrier to Genomics-Based Implementation of Precision Medicine. Front Med (Lausanne). 2022;9:757212. 10.3389/fmed.2022.757212.

43. Pejaver V, Byrne AB, Feng BJ, Pagel KA, Mooney SD, Karchin R, et al. Calibration of computational tools for missense variant pathogenicity classification and ClinGen recommendations for PP3/BP4 criteria. Am J Hum Genet. 2022;109:2163–2177. 10.1016/j.ajhg.2022.10.013.

44. Winder TL, Tan CA, Klemm S, White H, Westbrook JM, Wang JZ, et al. Clinical utility of multigene analysis in over 25,000 patients with neuromuscular disorders. Neurol Genet. 2020;6. 10.1212/NXG.0000000000000412.

45. Whiffin N, Minikel E, Walsh R, O’Donnell-Luria AH, Karczewski K, Ing AY, et al. Using high-resolution variant frequencies to empower clinical genome interpretation. Genet Med. 2017;19:1151–1158. 10.1038/gim.2017.26

46. Fiest KM, Sauro KM, Wiebe S, Patten SB, Kwon CS, Dykeman J, et al. Prevalence and incidence of epilepsy: A systematic review and meta-analysis of international studies. Neurology. 2017;88:296–303. 10.1212/WNL.0000000000003509

47. Koh HY, Smith L, Wiltrout KN, et al. Utility of Exome Sequencing for Diagnosis in Unexplained Pediatric-Onset Epilepsy. JAMA Netw Open. 2023;6:e2324380. 10.1001/jamanetworkopen.2023.24380

48. Thaxton C, Good ME, DiStefano MT, Luo X, Andersen EF, Thorland E, et al. Utilizing ClinGen gene-disease validity and dosage sensitivity curations to inform variant classification. Hum Mutat. 2022;43:1031–1040. 10.1002/humu.24291.

49. Clinical Genome Resource (ClinGen) PTEN Variant Curation Expert Panel. ClinGen PTEN Expert Panel Specifications to the ACMG/AMP Variant Interpretation Guidelines for PTEN. Version 3.1. 2024. 10.5281/zenodo.21421450.

50. Johnston JJ, Dirksen RT, Girard T, Gonsalves SG, Hopkins PM, Riazi S, et al. Variant curation expert panel recommendations for RYR1 pathogenicity classifications in malignant hyperthermia susceptibility. Genet Med. 2021;23:1288–1295. 10.1038/s41436-021-01125-w.

51. McCormick EM, Lott MT, Dulik MC, Shen L, Attimonelli M, Vitale O, et al. Specifications of the ACMG/AMP standards and guidelines for mitochondrial DNA variant interpretation. Hum Mutat. 2020;41:2028–2057. 10.1002/humu.24107.

52. Smith L, Bonkowski E, Prentice A, Cohen S, Lusk L, Parthasarathy S, et al. ACMG/AMP variant classification specifications from the ClinGen Epilepsy Sodium Channel Variant Curation Expert Panel. Genet Med. 2026;28:102615. 10.1016/j.gim.2026.102615.

