## Supplemental Document 1 for "Beyond the Laboratory Report: Multidisciplinary Reassessment of Genetic Variant Classification"

### Variant Management Conference - Submission Form

*Please submit a case that you would like to be reviewed during the Variant Management Conference. These meetings will occur virtually on the 2nd and 4th Wednesdays of every month, 1-2PM.*

*Members of the Center for Neurogenetics will analyze the variant and provide their assessment during the meeting. You (or another clinical member of your team) will be responsible for discussing your patient's clinical presentation, in the context of the gene/disorder. The group will then engage in a discussion aimed at determining the clinical significance of the genetic variant.*

*Upon submission of your case, you will receive an email notifying you of the date when your variant will be discussed. Please ensure that you or a designated team member can attend on that date.*

1. **Submitter's Name:**

2. **Submitter's Email:**

3. **Patient's MRN:**

4. **Patient's Genetic Testing Results (Upload file):**

   Please upload a copy of your patient's genetic testing report. If multiple variants are reported, please specify on question #5 which one you are requesting to be reviewed.

5. **If unable to upload genetic testing result, please provide:**
   - Genetic test (e.g., panel, exome sequencing, genome sequencing)
   - Genetic testing lab
   - Report date
   - Gene name
   - Gene transcript (NM_######)
   - Variant (c. AND p.)
   - Zygosity (e.g., heterozygous, homozygous, hemizygous)
   - Inheritance (e.g., mother, father, de novo, unknown)
   - Classification (e.g., benign, likely benign, VUS, likely pathogenic, pathogenic)

   If able to upload result, can write "N/A." If multiple variants detected on report, please specify which one(s) you would like to be reviewed.

6. **Why are you submitting this patient/variant? What specific questions and/or concerns do you have?**

7. **What is the urgency level of this review?** ("Urgent" applies to patients in critical condition and/or those who may experience changes in management/treatment depending on genetic variant/results)
   a. Urgent
   b. Non-Urgent
