## Supplemental Document 2 for "Beyond the Laboratory Report: Multidisciplinary Reassessment of Genetic Variant Classification"

1. **Please select the date of the conference you attended:** MM/DD/YYYY

2. **Please select your current role:**
   a. Attending Physician – Neurology
   b. Attending Physician – Other specialty
   c. Genetic Counselor
   d. Resident/Fellow

3. **Which group are you a part of:**
   a. Medical Genetics
   b. Prenatal Genetics
   c. Adult Epilepsy
   d. Pediatric Epilepsy
   e. Other: _______

4. **Did you learn anything new and/or useful during today's meeting?**
   a. Yes (Select all that apply):
      i. Disease mechanism
      ii. Application of variant interpretation guidelines
      iii. Clinical presentation of a genetic disorder
      iv. Other: _______
   b. No

5. **Will today’s discussion help you in managing future cases with possible genetic etiologies?**
   a. Yes
      i. Please elaborate: _______
   b. No

6. **Are you a care team member of a case that was discussed today?**
   a. Yes
   b. No

*Question #7 was only presented to respondents who answered “Yes” to Question #6.*

7. **Today’s discussion will:**

| | **Very Unlikely** | **Unlikely** | **Neutral** | **Likely** | **Very Likely** |
|---|---|---|---|---|---|
| **Lead you to order additional genetic testing for the patient/family** | | | | | |
| **Inform what information to discuss with the patient/family** | | | | | |
| **Improve your confidence in the diagnosis** | | | | | |
| **Make you reconsider the diagnosis** | | | | | |
| **Make you consider changes in patient management (e.g., referrals, medication, etc.)** | | | | | |
| **Improve your ability in managing this case** | | | | | |

8. **Are there any opportunities to improve the variant management conference? (Select all that apply)**
   a. Clinical presentation
   b. Variant interpretation
   c. Discussion
   d. Other: _______
   e. No suggestions
